# Bridging Vaccination Barriers for Zero-Dose Children in Urban Slums: Experiences from Implementing Human-Centered Design with Continuous learning in Addis Ababa, Ethiopia

**DOI:** 10.64898/2026.12.20.26370561

**Authors:** Dejene Duguma, Andamlak Asfaw, Yesunesh Teshome, Nigussie Terefe, Habtamu Belete, Moges Haile, Tosin Ogunsipe, Justin C Graves, Muluken Tesfaye, Iyual Hailu, Teshager Abebaw, Molla Tadesse, Kirsnesh Degu, Sinidu Mekuria, Melkamu Ayalew, Yohannes Lakew, Nancy Fullman, Jenny Sequeira, Tahir Mohammed, Rahel Belete, Finina Abebe Ware

## Abstract

**Background:** High immunization coverage and the assumption that access is ensured in urban settings mask populations that remain unreached, particularly in underserved slum settlements, where zero-dose children cluster amid intersecting social, economic, and health system barriers.

**Program Design and Implementation:** A learn-by-doing approach combining human-centred design and continuous learning embedding gender lens was applied in Woreda 14, Nifas Silk Lafto sub-city, Addis Ababa from June 2024–February 2026. Caregivers, community representatives, health workers, and managers were engaged throughout three interconnected phases: 1) diagnosis using qualitative methods to understand the drivers and their root causes 2) co-creation involving collaborative barnstorming and designing of interventions; and 3) intervention implementation with embedded continuous learning.

**Outcomes:** Diagnosis identified zero-dose status is driven by interconnected barriers across access, intent, readiness, and service delivery compounded by the absence of health facility or vaccination site in woreda 14, long waiting times, limited caregiver awareness, and high direct and opportunity costs. Co-creation resulted in an Optimize Outreach Services package: Community Vaccination Hubs, Integrated Outreach Delivery, and Advocacy for Outreach Resourcing. From January 2025 and February 2026, two community-vaccination hubs delivered vaccination to 100 zero-dose children aged 12–59 months, alongside other childhood vaccines and adult health services. Continuous learning enabled iterative adaptations that improved reach and community–health system trust. Caregiver feedback indicated high satisfaction with reduced travel and waiting time and access to multiple services at one location. Health system and community actors also took increasing roles in implementation and adaptation.

**Conclusions:** Reaching zero-dose populations in underserved urban settings requires not only identifying missed children but also understanding why they are missed and continuously adapting responses. Embedding iterative diagnosis, co-creation, implementation, and learning within routine health system planning and review can help address persistent barriers and improve reach to ZD and other underserved populations across diverse settings.

**Teaser Key Message:**

- In urban slums context, zero-dose children vaccination barriers are layered and interconnected: fixing one often exposes another. Combining human-centered design with continuous learning allowed an intervention to keep re-diagnosing barriers and redesigning its components as community needs evolve.

**Key Findings:**

- Diagnosis of ZD drivers showed that ZD status is shaped by a dynamic and layered mix of barriers, where addressing one constraint often uncovers another, highlighting the limitations of one-time diagnostic assessments and underscores the need for adaptive and people-centered solutions rather than delivery of a single fix.
- Embedding continuous learning in a human-centered approach allowed the intervention to keep re-diagnosing and redesigning its components as new barriers emerged. The transferable lesson is not outreach itself, but the bottom-up diagnosis-and-redesign logic applied to it, which could be layered onto routine immunization or other health program activities to improve responsiveness to local realities and strengthen local ownership.

**Key implications:**

- Program managers and implementers should meaningfully engage underserved community representatives, local leaders, and frontline health workers throughout diagnosis, co-design, implementation, and continuous learning to ensure interventions remain locally relevant and responsive to emerging challenges.

## Background

Immunization ranks among the most powerful public health tools ever developed, responsible for averting an estimated 154 million deaths and accounting for 40% of the global decline in infant mortality over five decades.^1–5^ However, in 2025, an estimated 13.5 million children worldwide remained zero-dose (ZD).^6^ defined as having never received a first dose of a DTP-containing vaccine during the first year of life^7,8^, with half of them concentrated in conflict-affected settings, remote rural communities, and urban slums^7,9^, leaving the world off-track to achieve the Immunization Agenda 2030 target of halving this number.^6^ Despite significant progress in reductions of under-five mortality^10,11^ and steady improvements in national vaccination coverage over decades.^12–19^, Ethiopia continues to face marked disparities in immunization performance across regions and geographic settings.^20,21^ In 2025, the country was estimated to have approximately 650,000 ZD children, nearly one million children fewer than in 2019.^6^ However, findings from the 2023 National Immunization Program Evaluation^21^ showed a national ZD prevalence of 25%, with wide regional variation, spanning from 1% in Addis Ababa to 41% in Somali region. The same study showed that ZD prevalence was higher across several factors, including low maternal education (50% among mothers with no or only primary education), pastoralist households (49%), home births (54%), and no ANC visits (72%), as well as low service availability and weak involvement of local leaders. Other prior work in Ethiopia showed that ZD and under-immunized children are often concentrated in missed and hard-to-reach communities, in areas of geographic and socio-economic inequities, and conflict affected areas.^7,22–24^

### Urban immunization challenges

Studies across low- and middle-income countries confirm that despite the proximity of health facilities in urban setting, underserved populations in slums and informal urban environments experience persistent inequalities in access to basic health services, including immunization utilization, driven by economic marginalization and limited access to health information.^25–28^ Similarly, different studies in Ethiopia have examined factors contributing to ZD status among children living in urban slums^28^ highlighting a spectrum of supply- and demand-side barriers that hinder equitable access to immunization services. Within the health system, key challenges include poorly-adapted static immunization service delivery models to the need of the urban community, gaps in identifying and engaging underserved urban populations during microplanning, and in some places, overcrowding at health facilities and subsequent poor experiences with health services.^25,26,29,30^ Among communities and families, identified barriers include gaps in the maternal health continuum of care (and thus gaps in referrals or linkages to routine immunization (RI) services), low availability of caregivers during working hours,^23^ and high indirect costs of missing work and/or paying for transportation.^23^ Subsequently, urban slums remain underserved despite physical proximity to many health services, and ZD children are not just missed by health systems but live in environments where multiple forms of deprivation converge.^31–33^

### Learn-by-doing (LxD) Approaches to Address Persistent Health Service Challenges

Human-centred design (HCD) is increasingly recognized as critical tool for strengthening immunization programs by uncovering the realities, needs, and preferences of caregivers and co-creating practical, locally owned solutions that improve access, demand, and equity in vaccination services.^34,35^ Its implementation across South Sudan, Ethiopia, Nepal, and Ghana demonstrate HCD’s power to uncover deeply rooted, location-specific barriers from clinic environment inequities to behavioral challenges, remote access gaps, and vaccine hesitancy that conventional assessments frequently miss.^35–38^ Despite its growing application, evidence remains limited on how co-created interventions are actually implemented in practice, what is learned through iteration, and whether HCD-derived solutions are sustained over time.^37,39–41^. Adaptive management^42^, which is a process of itérative action, monitoring, and learning, is conceptually well-aligned with continuous quality improvement^42,43^ and learning health systems^44–46^, making it a natural complement to HCD^47,48^ especially in tackling the persistent, context-specific barriers facing ZD populations, where one-size-fits-all approaches consistently prove inadequate. Although the two approaches share a conceptual commitment to iterative learning and responsiveness, they are rarely applied together comprehensively,^49–51^ and deliberate efforts to integrate them into responsive, user-centered practice are referred to as "learn-by-doing (LxD)"^52^ (Box 1).

Under the Zero-Dose Learning Agenda (ZDLA) initiative (Box 2),^53^ we applied an LxD to better understand root causes of ZD status and iteratively implement co-designed interventions based on local needs in an urban slum in Woreda 14 of Lafto (NSL) Sub-City, Addis Ababa, Ethiopia. With this program case study, we describe how we approached implementing LxD practices from diagnosis and co-creation through adaptive implementation and continuous learning to offer transferable lessons for implementers, program managers, and policymakers working to strengthen urban immunization and primary healthcare (PHC) delivery for underserved populations.

#### Box 1.

**Learn-by-Doing: where human-centered design and continuous learning connect**

“Learn-by-doing (LxD) is a general term for a set of approaches that can be used to better understand and address persistent health system challenges, supporting more flexible, efficient, and equitable health service delivery.

LxD embeds human-centered design, adaptive management or continuous quality improvement, and gender-responsive practices in routine health system workflows to improve processes, products or tools, and planning at different levels of the health system. End users, such as caregivers, community members, and frontline providers, work together with health program implementers to:

- Identify actionable drivers and root causes
- Co-design interventions to ensure feasibility, relevance, and ownership
- Continuously review and adapt interventions to identify what is working, what is not, and how they can be improved.”

#### Box 2

**Zero-Dose Learning Agenda**

“The Zero-Dose Learning Agenda (ZDLA) was a 2-year learning initiative to better understand how to accelerate progress toward the IA2030 goal of achieving a 50% reduction in zero-dose (ZD) children. Through ZDLA, partners applied learn-by-doing (LxD) techniques and practices in high-ZD settings to:

- Diagnose drivers of ZD and understand their root causes
- Work collaboratively with end-users, including caregivers, community leaders, healthcare workers, and government officials, to co-design, implement, and iteratively adapt interventions
- Reflect gender-related barriers and responsiveness
- Capture costing information

This two-year initiative (2023–2025) operated across select subnational areas in DRC, Ethiopia, India, Kenya, Nigeria, and Pakistan.”

## Program Description

### Setting and Context

Woreda 14 of NSL sub-city was selected for ZDLA work in consultation with the Addis Ababa Regional Health Bureau (RHB) due to its high concentration of underserved urban communities, ZD burdens, and persistent immunization challenges. As the capital city of Ethiopia, Addis Ababa is experiencing rapid urbanization, population growth, and continuous in-migration from all regions of the country. Although the city benefits from relatively strong health infrastructure compared to other parts of Ethiopia, access to essential health services, including immunization, remains uneven with some woredas without health facilities. Significant disparities persist among residents of urban slums, urban remote, outskirts and pockets areas where barriers to accessing life-saving healthcare services are common.

Urban slums in Woreda 14, NSL sub-city exemplifies these inequities in access to health services and is representative of a typical urban slum, characterized by a predominance of informal housing structures, a population composed of diverse low-income groups, rapid population growth due to rural-to-urban migrants who relocated in search of employment (Figure 1). There is limited access to essential services such as healthcare, clean water, and waste management, all of which contribute to increased vulnerability to vaccine preventable diseases and other health and related conditions. Notably, woreda 14 does not have a public health center (HC) or an urban health extension worker to provide routine PHC services, due to an administrative split from Woreda 1 in 2023. The absence of a designated health facility in Woreda 14 has led many residents to seek health services from facilities located in neighboring woredas, primarily Woreda 1 (Lebu) HC and Woreda 11 (Hana Mariam) HC. Access to these services was further hindered by geographical barriers and poor infrastructure, contributed to its unique RI delivery needs.

**Figure 1.**
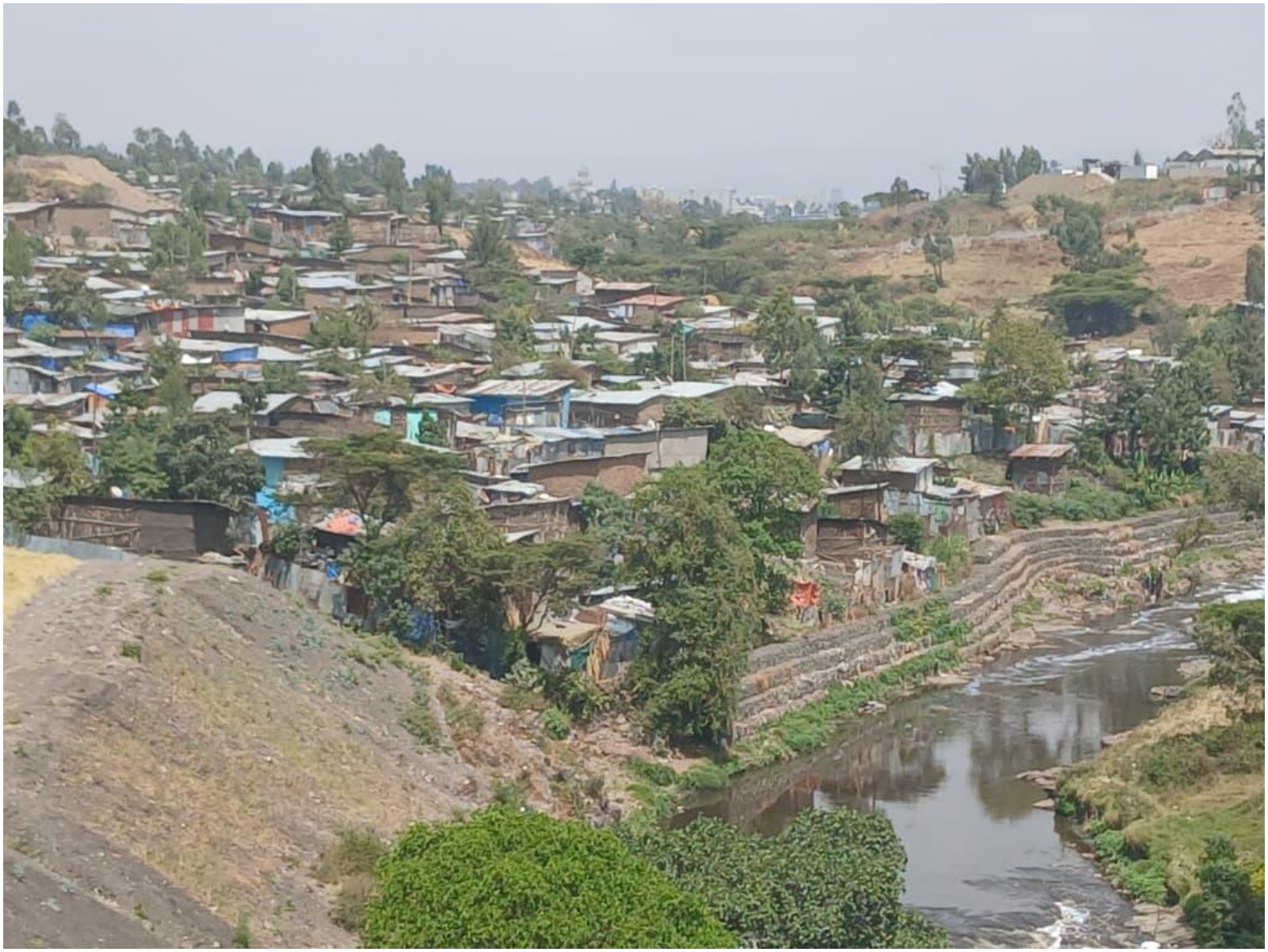
Kersa Bella Area of Woreda 14 slum, NSL Sub City, Addis Ababa. (Photo: CHAI Ethiopia)

## Program Design and Implementation

### Overview

The ZDLA intervention in Woreda 14 was implemented from June 2024 to February 2026 through three interrelated phases (Figure 2). Throughout the implementation period, Learning X Design (LxD) principles (Box 1) were applied and adapted to the unique context of the urban slum setting. The three phases included:

1. **Diagnosis**: Identifying and exploring drivers of ZD status
2. **Co-creation**: Collaboratively designing solutions with zero dose caregivers and other relevant stakeholders
3. **Implementation with continuous learning**: Implementing, adapting, and refining interventions.

**Figure 2:**
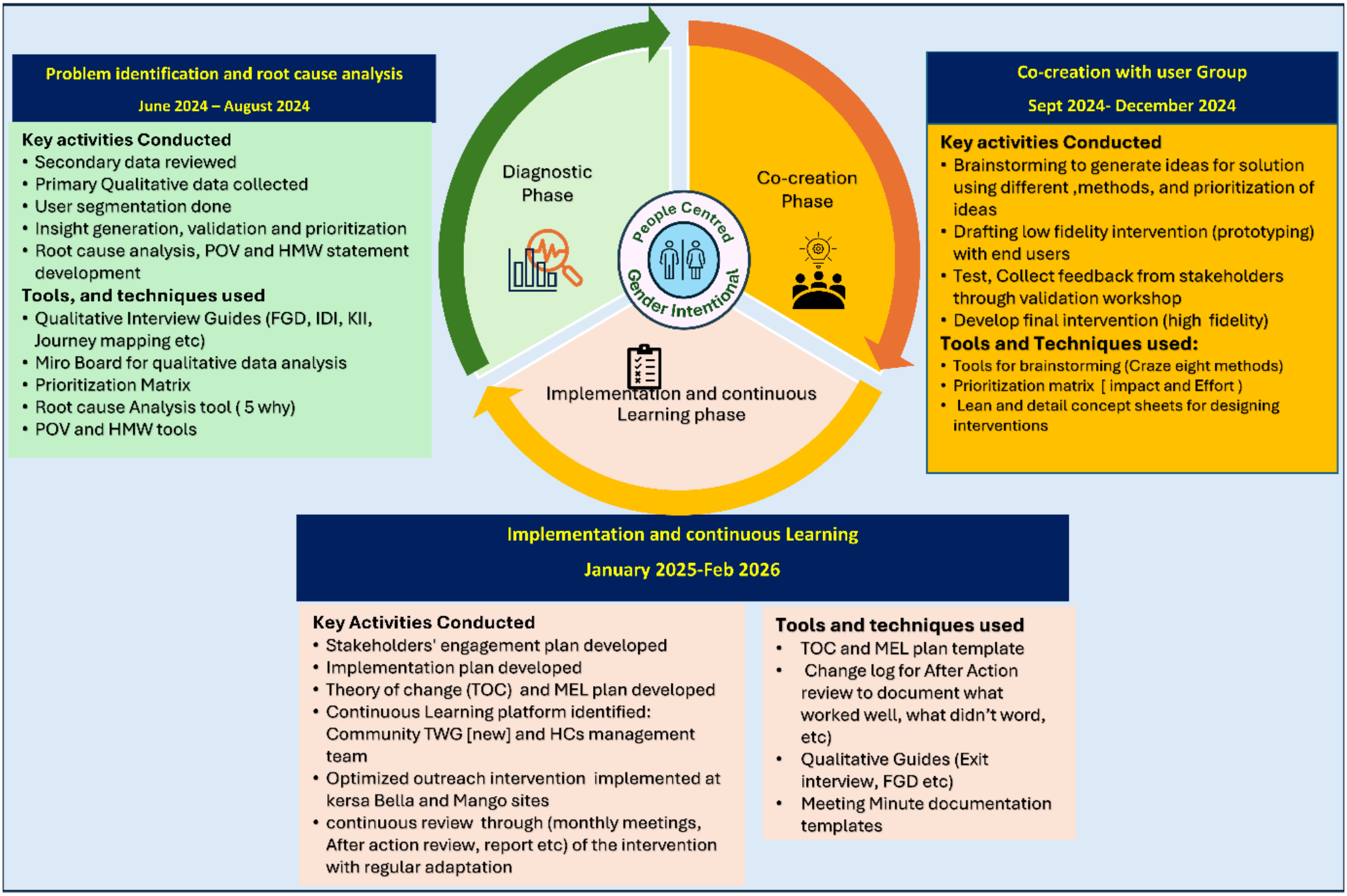
Summary of LxD implementation phases, key activities, and tools or techniques used

### Phase 1: Diagnostic Phase: Understanding drivers of ZD

#### Overview

The initial diagnostic phase focused on building a deep understanding of ZD drivers using a combination of secondary and primary data sources. Secondary data review was conducted to understand the context of ZD status, immunization program performance, community engagement, and the setting of Woreda 14 urban slum. Primary data collection employed qualitative methods encompassing focus group discussions (FGDs), in-depth interviews (IDIs), and key informant interviews (KIIs) from ZD caregivers (both mothers and fathers), health care workers, health managers at different levels, and community representatives. Complementary techniques such as case studies and journey mapping^35^ which traced caregivers’ experience across the immunization journey and identify specific points where and why they faced barriers. Insights from this phase helped the team understand underlying needs and informed them about the design of context-specific interventions through HCD processes. A gender-intentional approach was applied across data collection tools, collection processes, and analysis to capture gender-specific gaps, systematically identify key barriers and examine how these intersect with zero-dose drivers to inform gender-responsive interventions. **Error! Reference source not found.**In this phase, data c ollection, analysis, and synthesis were informed by the Exemplars in Global Health (EGH) Vaccine Delivery Framework, a conceptual model describing a spectrum of demand- and supply-side drivers of vaccination (Box 3).^54,55^

##### Box 3

**Exemplars in Global Health (EGH) Vaccine Delivery Framework**

“The EGH Vaccine Delivery Framework conceptualizes barriers to immunization across four interrelated domains—intent, access, readiness, and service delivery—providing a structured lens to understand zero-dose and under-immunization:

- **Intent**: How awareness and knowledge, attitudes and perceptions, norms, and agency contribute to caregiver decision-making and ultimately their intentions to vaccinate.
- **Access**: The physical, financial, and logistical ability of caregivers to reach vaccination services, including distance, cost, and time constraints.
- **Readiness:** Capacity of the health system to deliver services, including availability of trained staff, supplies, infrastructure, and community outreach mechanisms.
- **Service delivery**: How services are provided, including the quality of interactions, timeliness, responsiveness, and overall care experience.

Together, these domains highlight how interconnected demand and supply-side factors shape immunization outcomes and guide the design of context-responsive interventions.”

### ZD driver data collection, analysis, and synthesis

Participant recruitment followed a purposive and iterative approach consistent with HCD principles within LxD. HCWs and community representatives helped identify caregivers of ZD children within the woreda, while ongoing data collection allowed us to refine questions and pursue emerging themes. Engagement continued until thematic saturation was reached across user groups, after which analysis was done to synthesize and key findings generated.

We engaged five user groups around ZD driver identification and root cause analysis (RCA), with a total of 49 participants: 1) ZD mothers; 2) ZD fathers; 3) HCWs; 4) community representatives (e.g. sub-kebele leaders, religious leaders, women’s association representatives, etc.) and 5) immunization program managers and stakeholders from the NSL sub-city, Addis Ababa RHB, Ministry of Health (MOH), and immunization partners. All user group members remained engaged throughout the iterative LxD process, contributing to problem diagnosis, validation of insights, solution prototyping, and refinement, culminating in the co-creation of the final intervention design through consensus-based decision-making (Table 1).

**Table 1:** Number of LxD Workshops Conducted and Participants.

| **LxD workshops conducted** | **Number of Workshop Days** | **Types of participants per workshop** |  |  |  |  |  |  |  |
|  |  | **ZD mothers** | **ZD Fathers** | **Community representatives** | **HCWs and HEWS** | **Health Managers** | **Immunization partners** | **Others** | **Total participants** |
|---|---|---|---|---|---|---|---|---|---|
| **Diagnostic Phase** |  |  |  |  |  |  |  |  |  |
| Insight validation, driver prioritization | 1 | 17 | 10 | 7 | 8 | 7 |  |  | 50 |
| Root cause analysis and prioritization | 1 | 17 | 10 | 7 | 8 | 7 |  |  | 50 |
| **Co-creation Phase** |  |  |  |  |  |  |  |  |  |
| Brainstorming solution and prototyping (low-fidelity intervention session) | 2 | 17 | 10 | 7 | 10 | 7 |  |  | 53 |
| HCD Validation workshop | 1 | 12 | 8 | 7 | 9 | 11 | 11 | 3 | 62 |
| Co-design of final low-fidelity intervention with detailed concept sheet | 2 | 17 | 10 | 7 | 10 | 7 |  |  | 53 |

***Note:*** Most user-group participants remained consistent across the LxD activities from diagnosis through co-creation, enabling continuity and iterative engagement. The HCD validation workshop included additional stakeholders from the Ministry of Health, Addis Ababa Health Office, immunization partners, and other key stakeholders to review and validate the proposed interventions. The workshops were facilitated by the Project team and government staff.

Following finalization of data collection, qualitative data was downloaded and analyzed using Miro, a collaborative online whiteboard tool, to support clustering (grouping similar responses and observations), thematization (identifying recurring patterns and themes across the clustered data), and insight generation (drawing actionable conclusions from the identified themes). This analysis process was carried out by the project team with a high level of interaction and discussion among team members that fostered clarity of insights and a shared understanding of the findings.

The ZD drivers’ analysis for Woreda 14 indicated that ZD status was not attributable to a single factor but a compounding interaction of behavioral, social, economic, and health system barriers (Supplementary Table 1). On the demand side, although caregivers generally recognized the importance of vaccination, this awareness did not consistently translate into bringing ZD children to immunization services. Weak community norms supporting routine vaccination, high indirect costs such as lost wages and transportation expenses, and household decision-making dynamics further constrained caregivers’ ability to access and utilize vaccination services. Health system constraints further deepened these challenges, as overburdened facilities serving multiple woredas led to long wait times, poor client-provider interactions, and inadequate outreach services leaving families with limited entry points into the system. These barriers were especially acute for the many recently relocated families from other regions, who faced additional layers of language barriers, sociocultural isolation, and financial instability.

### Root causes analysis and “How Might We” questions to inform co-creation

Building on the findings, the identified drivers were iteratively validated and prioritized with user groups based on perceived severity, and community concern. Participatory root cause analysis (RCA) using “5 Whys” technique,^57^ was conducted to explore underlying causes for prioritized drivers. The RCAs were then translated into “How Might We” (HMW)^58^ to frame the challenges as opportunities for solution development and guide the subsequent co-creation and design process. These approaches supported consensus-building and fostered shared ownership of potential solutions among the different user groups. In total, nine prioritized root causes and corresponding HMW statements were generated across all domains (intent, access, readiness, and service delivery) (Supplementary Table 1).

### Phase 2: Co-creation Phase: Brainstorming, Designing, and Prototyping Interventions

From September 2024–December 2024, intervention options were iteratively co-designed and prototyped with user groups including ZD caregivers, stakeholders and health system actors at the service delivery and management level. The process began with ideation workshops where all user groups actively participated, applying structured HCD techniques like Crazy-Eights technique^59^ to facilitate intervention brainstorming around the prioritized root causes.

After generating and clustering intervention ideas, prioritization using a feasibility and impact decision matrix identified nine priority ideas for interventions across user groups (Supplementary Table 1). These were co-created into low-fidelity prototypes and subsequently refined into high-fidelity intervention using detailed concept sheets (Supplementary Figure 1; Supplementary Figure 2) through iterative stakeholder validation workshops (Table 1) to ensure contextual relevance, feasibility, and alignment with community needs and health system capacities. Following consultations with stakeholders, end users, and health system counterparts, prioritized concepts were merged in a three-pronged intervention package known as Optimized Outreach Services (Figure 3; Supplementary Table 2).

**Figure 3.**
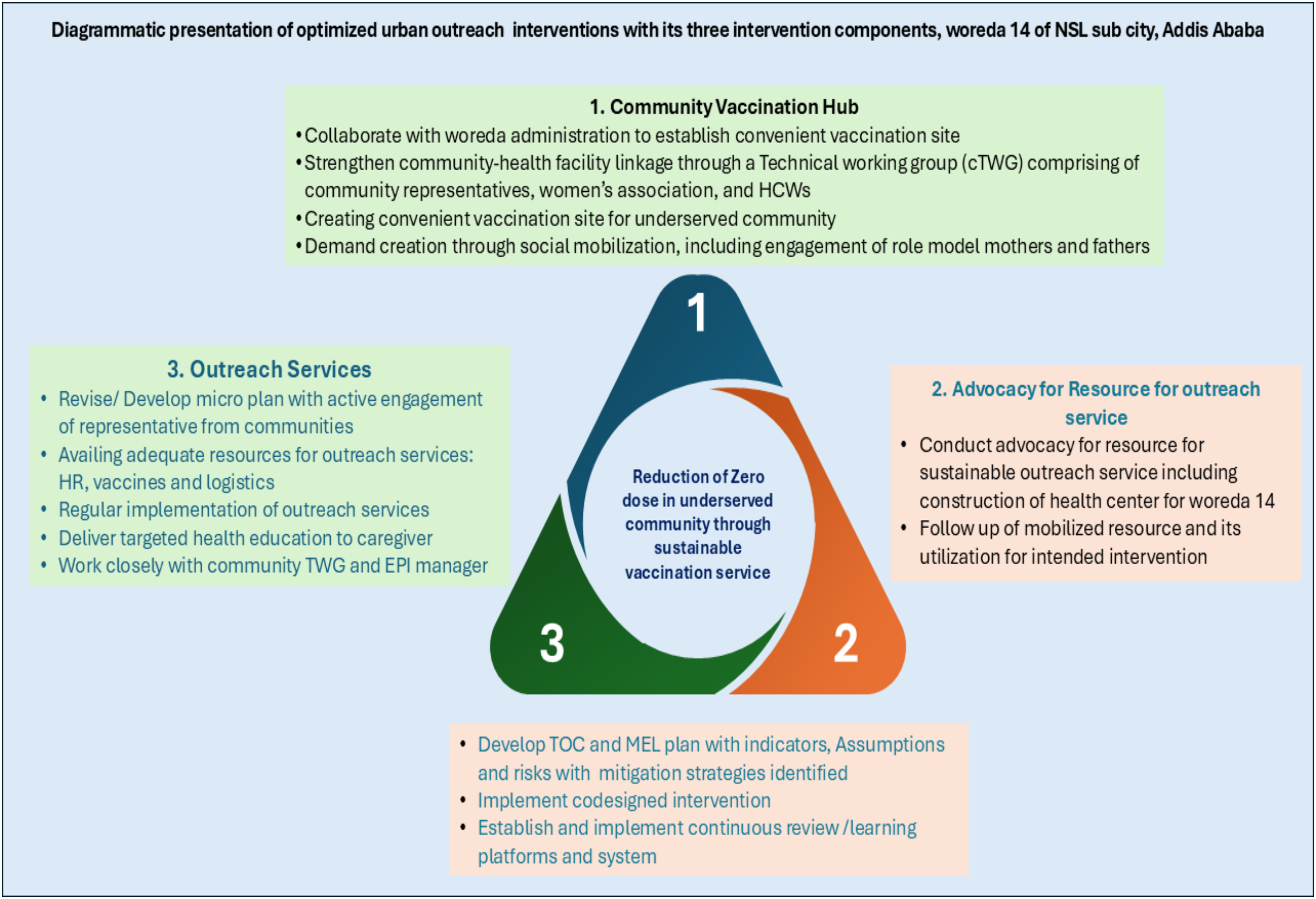
Overview of the Optimized Outreach Services intervention package in Woreda 14.

### Optimized Outreach Services Intervention package co-designed by end users

Optimized Outreach Services Intervention was designed to address multiple, interrelated drivers and root causes of ZD: physical barriers to service access, indirect costs faced by caregivers, high workloads and corresponding long wait times at neighboring health centers, and weak linkages between communities in Woreda 14 and existing health system structures. At the community level, the intervention directly supported the delivery of outreach-based RI services as well as a broader suite of child and adult health services; in parallel, at the system level, efforts to improve processes (e.g., microplanning with communities) and resourcing involved a longer-term lens toward local ownership and sustainability. To support the adaptive and responsive outreach services during implementation, continuous learning platforms and practices were created as vital design component of the intervention. Our approach for continuous learning was three-fold:

1. *Community Technical Working Group (cTWG):* A new community-level review platform was established as there was no previous community platform that liaison directly with community health system for routine review and feedback. The cTWG meets monthly to review progress, share experiences, provide structured feedback, identify emerging challenges, and make necessary adaptation and facilitate communication with health centers to support timely adaptation and strengthen implementation.
2. *Existing performance review platforms:* To avoid parallel monitoring systems and additional workload, LxD was integrated as a standing agenda item in health center and sub-city performance review meetings to track implementation progress and inform adaptive decision-making.
3. *After-Action Review (AAR) and field visits:* Planned to be conducted twice a year with communities, the health system and immunization partners to systematically assess what worked and what did not work, identify challenges and areas for improvement, document adaptations, and capture key lessons learned. Findings, action points, and adaptations were documented through change logs (Supplementary Table 3). Following co-creation, Theory of Change was developed to map how the integrated intervention would address prioritized barriers and contribute to reducing ZD status, while supporting continuous learning through ongoing testing and adaptation (Supplementary Figure 3). A corresponding Monitoring, Evaluation and Learning (MEL) plan was developed, defining indicators, data sources, collection frequency, and responsible actors for the implementation period; these indicators were then used to support continuous learning, timely data-driven decisions, and adaptive refinement of the Optimized Outreach Services intervention (Supplementary Table 4).

### Phase 3: Intervention Implementation and Continuous Learning

#### Implementation Overview

The Optimized Outreach Services package comprised three pillars: 1) Community Vaccination Hubs, bringing fixed outreach sites into the community; 2) Integrated service delivery and 3) advocacy for outreach resourcing (Table 2). Outreach services were delivered across two community-identified hubs via bi-weekly sessions at Kersa Bella and Mango, supported by Lebu (Woreda 1) and Hana Mariam (Woreda 11) health centers respectively.

**Table 2.**
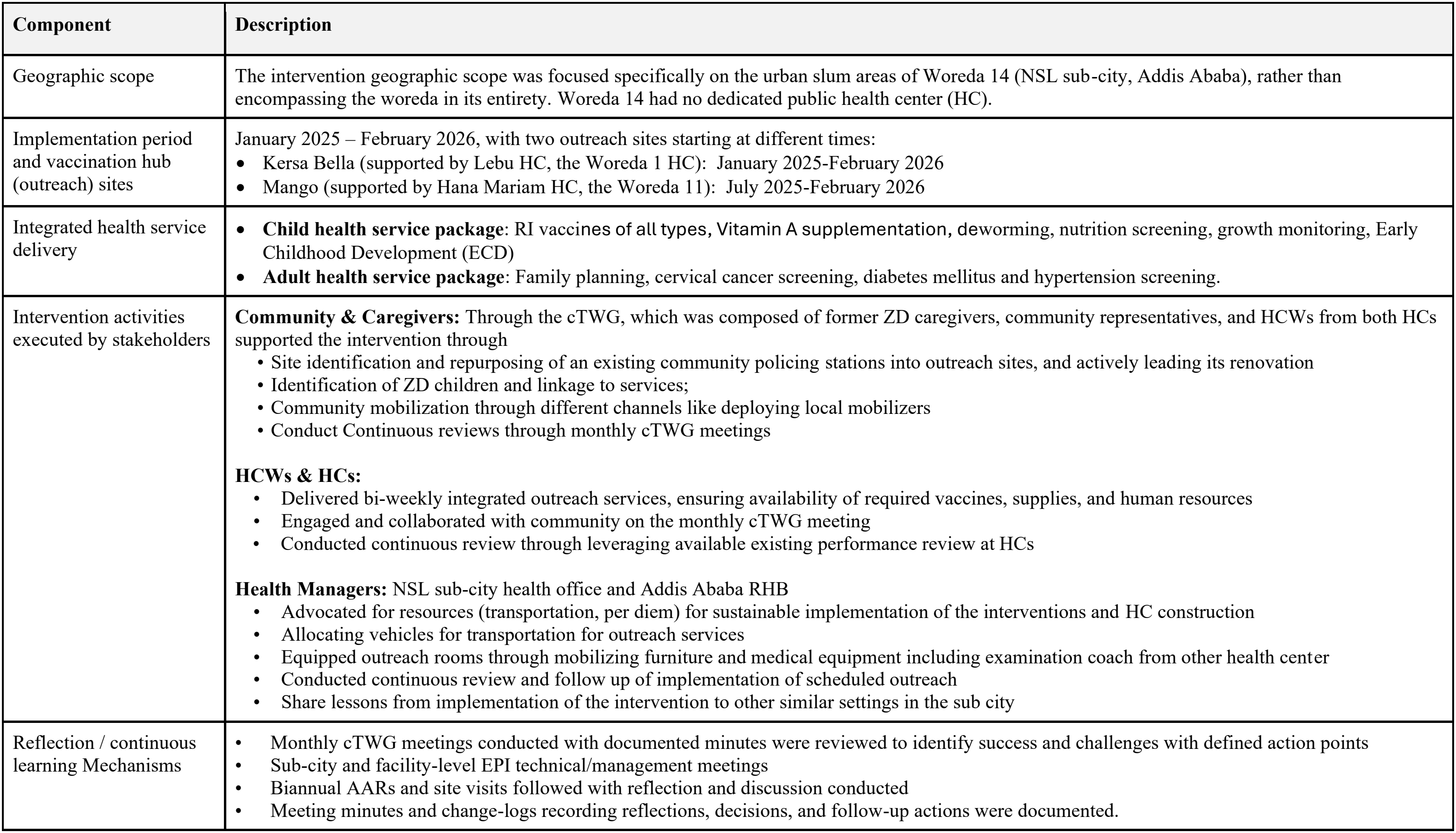
Optimized Outreach Services Intervention Implementation Overview and Delivery Arrangements.

#### Implementation outcomes

This section presents key successes from the Implementation of Optimized Outreach Services intervention, alongside challenges identified and adaptations made in response, illustrating how continuous learning supported implementation progress over time. Intervention outcomes were assessed through triangulation of multiple complementary data sources (Supplementary Table 4) including monthly exit interviews of caregivers, follow-up FGDs with ZD caregivers, TWG meeting minutes, and routine health facility reports derived from outreach-site tally sheets and registers. Beyond informing outcome findings these data supported ongoing review and feedback, enabling real-time, evidence-based learning, adaptation, and continuous improvement throughout implementation.

### Implementation successes

Several implementation successes emerged across three interconnected themes: improved caregiver experience, enhanced service delivery, and stronger collaboration and ownership among local actors (Table 3). For caregivers, service satisfaction marked gains, with all exit interviewees reporting that they felt welcome and respected. Integrated service delivery appeared to contribute to this experience by reducing the time, travel, and opportunity costs of seeking care, particularly for families balancing multiple competing priorities. By bringing several services together at a single outreach site, each visit offered greater value to families and reduced the need for multiple trips to health facilities.

**Table 3.** Successes associated with Optimized Outreach Services intervention and overall LxD implementation.

| **Theme group** | **Theme** | **What we observed** |
|---|---|---|
| **Service delivery** | Predictable, and consistent outreach service delivery with minimal interruption | Most planned bi-weekly sessions were delivered as scheduled; disruptions from competing priorities were managed through advance rescheduling and early notification to the community, helping maintain consistency and caregiver trust. |
|  | Service delivery adapted to community needs | The frequency of outreach sessions in Kersa Bella was adjusted during implementation, initially weekly to address an early backlog of ZD children and later reduced to bi-weekly once the backlog had been cleared. The adjustment demonstrated the use of implementation learning to adapt service frequency to changing needs |
| **Caregiver experience** | Increased caregiver trust and satisfaction with service delivery | Caregivers' dissatisfaction with RI services identified during diagnosis phase was systematically addressed through co-designed intervention and continuous review.<br>Exit interviews found consistently high satisfaction at two points: 100% of 24 caregivers (May 2025) and 100% of 15 caregivers (November 2025; 73% satisfied, 27% very satisfied), all reporting they felt welcomed and respected. |
|  | Reduced access burden for caregivers | Bringing services closer to communities’ reduced travel, waiting time, and transportation costs for caregivers.<br>Caregiver experience:<br>A father explained: *“Here there is no travel, no long waiting, no cost of taxi while the quality is same as we receive at HC.”* |
|  | Benefits of integrated health service delivery | Bundling immunization with Non-Communicable Diseases screening and other health services increased the value of each visit and gave caregivers additional reason to return.<br>One mother described the site as one that “truly has it all,” while asking that antenatal care be added — a sign that the response deepened trust and demand rather than only meeting the need it was designed for. |
| **Collaboration** | Strengthened health system connections with communities | Urban slum communities in Woreda 14 had been largely detached from the health system before the Optimized Outreach Services intervention.<br>Through the LxD approach, this shifted into active participation in system-level activities: cTWG members identified sites, mobilized caregivers, and identified ZD children directly, even extending into facility-level processes and supporting government-led catch-up vaccination campaigns. |
|  | Successful multi-level collaboration | Health centers, the NSL sub-city office, the Woreda Administration and police offices, and the cTWG sustained coordinated integrated service delivery, resolving issues surfaced through continuous learning and following agreed action points. |
| **Ownership and Scale up** | High health system ownership | NSL sub-city and HC advocacy secured transportation and per diem support that kept sessions regular, functioning as an ongoing enabling condition rather than a one-time input. This is a signal for government buy-in of the intervention.<br>Such efforts have been extended to jointly advocating for land and budget allocation to construct a permanent HC in Woreda 14. |
|  | Growing interest in scale-up of interventions and LxD approaches | NSL sub-city has prioritized Woreda 2 and Woreda 9 for a scale-up of the LxD approach.<br>Site visits, discussions with local health facility staff, experience-sharing sessions from Kersa Bella and Mango sites, and selection of focal persons in each woreda have followed, alongside identification of key immunization bottlenecks affecting antigen coverage more broadly. Blueprints for integrated outreach service delivery, as informed by the Kersa Bella and Mango sites, were developed to inform temporary fixed sites, showing a shift toward NSL sub-city and Addis Ababa RHB ownership over time. |

The establishment of Community Vaccination Hubs also strengthened health system-community links. Through continuous review and joint meetings with health facilities, community members actively participated in immunization activities, identifying and linking ZD children to services. Strong collaboration across sub-city showed how coordinated, multi-level efforts yield tangible gains, including secured resources for ongoing outreach at vaccination sites and exploration of expanding LxD approaches and integrated service delivery into two additional woredas in NSL sub-city.

### Implementation challenges experienced and key adaptations

Challenges emerged across the diagnosis, co-creation, and implementation phases, requiring adaptations (Table 4). During the diagnosis phase, identifying ZD families for interviews and enrolling them in HCD workshops was challenging. The project team had to conduct house-to-house searches and index-based tracing to reach them. Furthermore, low literacy of caregivers limited participation in standard facilitation, so visual, color-based, and simplified tools replaced written and complex tools, and caregivers were supported individually.

**Table 4.** Key challenges experienced and corresponding adaptations for the Optimized Outreach Services intervention and overall LxD implementation.

| **Challenges experienced** | **How adaptations were made** | **Changes observed** |
|---|---|---|
| Health-system actors initially found it challenging to apply the HCD approach alongside existing planning and review practices.<br>During early co-design, discussions sometimes tended to focus on actions expected from health-care workers rather than on underlying system and user-level challenges requiring broader health-system action.<br>Existing health-center review meetings were primarily oriented towards routine reporting and performance monitoring, rather than as mechanisms d space for reflection on implementation challenges and joint problem-solving. | Health-system actors were engaged throughout diagnosis, co-creation, implementation, and continuous learning, creating repeated opportunities to work directly with user and provider experiences, and jointly identify solutions.<br>At health-center level, a focal person (the MCH Coordinator) was assigned to track implementation progress and emerging challenges and bring these as a standing agenda item to routine review meetings. | Over successive review cycles, implementation challenges and agreed actions were increasingly discussed alongside routine performance reporting. Issues requiring joint discussion with community actors were brought to the cTWG for discussion and follow-up.<br>The shift from routine reporting towards adaptive problem-solving was gradual, developing through repeated practice, reflection, and engagement. |
| The absence of urban Health Extension Workers (HEWs) meant that some households were not routinely reached through the usual community health platform, leaving gaps in the identification of children who had not received any routine vaccination (ZD children) | Through ongoing review and discussion, the sub-city health office and health-center managers identified an opportunity to use existing Early Childhood Development (ECD) workers, government-employed community-level workers who routinely visit households to support young children’s (0–6 years) development through parenting education, early stimulation, and monitoring of growth and developmental milestones. Their existing household visits were adapted to include identification of ZD children and linkage to vaccination outreach services, allowing the program to extend its reach without creating a new community-level workforce. | ECD workers began identifying ZD children during their household visits and linking identified children to outreach sites, extending contact to households that might otherwise have remained unreached.<br>Initially, the results were insufficient. However, continuous review of performance, coupled with regular engagement of cTWG members and their supervisors, led to improved identification of ZD caregivers by ECD workers and stronger linkage to immunization services. |
| Low utilization despite improved physical access: Although vaccination services had been brought closer to the community through bi-weekly outreach sessions, utilization remained low in Horsisa sub-village. | A second round of driver diagnosis was undertaken to better understand why improved physical access had not translated into greater utilization and to co-create solutions for adapting intervention implementation to respond to local needs (see Box 4 for details).<br>The adaptation focused on strengthening connections between caregivers, trusted community actors, and health workers, while also broadening coordination among actors involved in community mobilization and service delivery. | The adaptation strengthened peer-to-peer information exchange and provided initial navigation support for caregivers, including guidance on where and how to access outreach vaccination services.<br>Coordination between community representatives, ECD workers, Women’s Associations, and health-center staff also became more closely linked to mobilization and identification of ZD families. However, broader changes in vaccination utilization were still emerging during the reported implementation period |
| Establishing the Mango site took substantially longer than anticipated because use of the physical space required formal negotiation with the Woreda Administration and police office, which controlled the site. | The formal support letter was sent by the Sub-City Health Office to the Woreda Administration and Police Office. This was complemented by in-person discussions and visits by Sub-City and health-center teams, together with cTWG representatives, to the Woreda Police Administration. These engagements focused on discussing and agreeing on a shared-use arrangement that would allow the outreach site to operate within the existing use of the space. | Following formal communication and agreement, the Woreda police office granted shared use of Mango community policing site. Outreach sessions subsequently began operating according to the agreed schedule without disruption, allowing the planned service delivery arrangement to be implemented. |
| Most of the zero-dose (ZD) families identified in the urban slum of Woreda 14 were daily-wage informal workers.<br>Therefore, participating in co-design and continuous learning sessions during working hours competed directly with their income-generating activities, making participation difficult to prioritize without risking loss of income. | Engagement sessions were scheduled flexibly to avoid participants’ working hours (e.g Sundays). Transportation costs were reimbursed, and participants were compensated for time lost when participation could not be scheduled outside working hours, reducing the financial burden associated with taking part in the process. | ZD caregivers remained engaged across all LxD phases. The adapted arrangements enabled continued participation while reducing the financial and opportunity costs that could otherwise have prevented workers from taking part. |
| Language differences between predominantly Amharic-speaking health-facility staff and Wolaitigna-speaking migrant caregivers limited caregivers’ access to vaccination information and made it more difficult for some families to navigate available services | Community Technical Working Group (cTWG) members, peer mothers and fathers who had previously been zero-dose (ZD) and spoke with Wolaitigna were engaged to provide health education and translation support during bi-weekly integrated outreach services. They also shared information about outreach locations and supported caregivers in navigating and accessing the services | Wolaitigna-speaking caregivers received health education in a language they could understand during bi-weekly integrated outreach sessions, with peer support helping them identify the appropriate service location and navigate access to vaccination services. This created a more accessible channel for vaccination information and reduced reliance on communication directly from predominantly Amharic-speaking health-facility staff. |

The hardest adaptation was institutional rather than technical: health-system actors initially perceived HCD as a list of actions for health workers rather than as a process for understanding system- and user-level causes and solving problems, while routine review meetings left little space beyond performance reporting. Assigning a focal person and making implementation challenges a standing agenda item gradually shifted these processes towards joint problem-solving over successive review cycles. Across these phases, continuous learning and joint problem-solving enabled emerging challenges to be identified, reviewed, and adapted rather than allowed to persist, allowing LxD implementation to remain responsive to local realities.

Another challenge was addressing low service utilization in the Horsisa area of Woreda 14. Through LxD’s second-level driver diagnosis, caregivers helped identify underlying barriers, leading to adaptations such as engaging, trusted ambassador families who shared the language and background of newly arrived zero-dose caregivers and strengthening local coordination. The detail of second level driver analysis along with cocreated interventions are described in Box 4 below.

#### Box 4.

**The Horsisa Redesign: Adapting Intervention Implementation to Respond to Local Needs**

**The need:** Despite ensuring accessibility of vaccination services at the nearest possible site, a review of vaccination data at the sub-village level revealed that caregivers in Horsisa sub-village continued to under-use services despite multiple rounds of outreach services provided at the Kersa Bella site.

**How it was learned:** Utilization gaps in Horsisa were first identified during a routine cTWG monthly meeting, prompting a joint site visit by cTWG members and HCWs which led to a follow-up FGD with newly identified ZD caregivers, followed by a RCA involving relevant stakeholders, including the newly identified ZD parents. Rather than initiating a new diagnostic process, the team reapplied the original diagnostic approach to validate and better understand the underlying drivers of low immunization uptake. This surfaced fear of judgment over lack of antenatal care or home delivery, limited awareness of vaccine-preventable disease, cultural beliefs such as the “evil eye,” economic and time constraints, and language barriers among Wolaitigna-speaking caregivers at predominantly Amharic-speaking facilities. Two drivers were prioritized: 1) limited connections with trusted messengers for information; and 2) weak coordination between community representatives, ECD staff, and health workers.

**What was adapted, and what happened:** Applying LxD principles, two substantial adaptations were made:

- First, the role of ‘ambassador mothers’ already active in the cTWG was strengthened and broadened to include both mothers and fathers who matched migrant ZD caregivers on language (Woaitigna) and livelihood background. Furthermore, ZD caregivers were linked to Women’s Associations for economic empowerment and support for enrolling in community-based health insurance. All together, these adaptations increased peer-to-peer information exchange and identification of newcomers, with more caregivers guided directly to nearby outreach sites.
- Second, the cTWG itself was reconstituted into a broader coordination platform led by HC managers and now including ECD workers and Women’s Associations alongside community representatives since the original group had limited mechanisms for linking these actors together. This adaptation produced closer collaboration on site selection, mobilization, and beneficiary identification, and contributed to an effective catch-up vaccination campaign hosted at the outreach sites.

### Integrated service delivery outcomes

From January 2025 to February 2026, a total of 100 ZD children aged 12-59 months received their first dose of pentavalent vaccine. In addition, the Optimized Outreach Services intervention benefited children well beyond those who were ZD, with more additional doses of vaccines given to both under one and above children. Receipt of measles-containing vaccine (MCV) was particularly notable, with more than 200 children receiving MCV1 and approximately 386 children receiving MCV2 doses among those aged over 12 months (Supplementary Table 5). Integrating health services beyond RI doses demonstrated that immunization platforms can serve as broader entry points for addressing the multiple health needs of urban slum households. For instance, children could receive nutrition screening and supplements alongside RI doses, while adults with non-communicable diseases (NCDs) or NCD risk factors were able to receive diagnoses or referrals for further treatment (Supplementary Table 6). Bringing integrated health services closer to underserved communities spared caregivers from visiting multiple points of care. This made outreach valuable beyond childhood vaccination, engaging the wider household and strengthening trust between communities and the health system.

### LxD principles and their applications to Optimized Outreach Services intervention implementation

Applying LxD principles in practice generated insights beyond the intervention outputs themselves (Table 5). These elements were practiced iteratively rather than as one-time steps, allowing emerging issues to be revisited and adaptations to be made over time. Driver analysis was revisited to uncover a second layer of causes; co-design was reused to address emerging implementation barriers, and review platforms became spaces for adaptation rather than monitoring alone. These iterative practices, rather than the specific solutions developed for Woreda 14, are the elements most relevant for consideration in other settings.

**Table 5.** Key Insights by LxD domain.

| **LxD domain** | **Key insights gained from LxD implementation** |
|---|---|
| Identify problems and root causes | **Regularly review and validate root causes**<br>Driver analysis throughout intervention implementation was treated as an ongoing practice rather than a fixed step completed once. The top-ranked, most visible ZD driver (physical access) was addressed first, after which a second layer of drivers which are weak trust and fragmented coordination became visible and were investigated through additional root cause analyses with end users. |
| Brainstorm and co-design | **Design with people through empathy, co-creation, and iteration**<br>The Optimized Outreach Services intervention was grounded in understanding the lived experiences of caregivers, health workers, and institutional stakeholders, fostering mutual empathy and shared ownership. The "How might we...?" approach was repeatedly used to transform emerging implementation challenges into opportunities for collaborative redesign, including engaging the Woreda Administration and police office as partners in establishing the Mango site and bringing in language-matched ‘ambassador families’ to lower barriers for linguistically isolated caregivers. |
| Implement and adjust | **Continuous learning as a mechanism for adaptation, not simply monitoring**<br>Community TWG meetings, facility reviews, exit interviews, AARs, and site visits converted routine data and caregiver feedback into iterative improvements, including adjustments to outreach frequency and new mobilization channels, functioning as the mechanism that kept the intervention's design current and responsive to the evolving needs of the community. |
| Gender intentionality | **Design for equitable participation rather than assumed caregiver roles**<br>A gender lens shifted child health from being viewed primarily as a mother's responsibility to a shared household responsibility. The optimized outreach intervention eased key socioeconomic barriers faced by ZD mothers in underserved communities by bringing integrated services closer to them. This reduced travel costs, time burdens, lost income, and waiting times while improving access to health counseling and services like cervical cancer screening, and family planning services through a single visit.<br>Integrated service also attracted men to the Community Vaccination Hubs, with NCD screenings offering men a reason to enter a historically women-coded space. This helped men to improve their own healthcare-seeking behaviors in addition to supporting their families’ health needs (e.g., bringing their children in for vaccination or other services). |
| Ownership and learning cultures | **Ownership through co-creation and co-implementation, not handover**<br>Stronger health system ownership occurred because healthcare workers, sub-city staff, and RHB Managers were actively involved in diagnosis, design, implementation, and review, enabling them to lead expansion of the intervention to Woreda 2 and Woreda 9. |

## Reflections and Implementation Lessons Learned

The LxD approach in Addis Ababa urban slums setting provided a participatory process for identifying the drivers and root causes of ZD status, co-creating and implementing optimized outreach interventions with end users and health system actors, and continuously adapting solutions as new barriers emerged. Early results showed improved access to immunization services, increased service uptake, and greater health system responsiveness. These experiences demonstrate the value of combining HCD with continuous learning to ensure intervention relevance, local ownership, and sustainability, while informing scale-up of the intervention as well as LxD approach to routine immunization and primary health care programs in similar settings. Key implementation lessons and recommendations are presented below.

### Key lessons learned through LxD implementation

#### Understanding Urban Slum Context Requires Looking Beyond Coverage Data

Understanding the realities of urban slum communities is essential because aggregate immunization coverage can conceal pockets of children who remain consistently unreached. The coverage data masked the lived reality of the urban slum dwellers, limiting understanding of why children remained unvaccinated and contributing to the persistence of zero-dose children. Diagnosis revealed that these children were ZD not simply because of a single driver but because of intersecting social, economic, and structural barriers currently not addressed by the health system through routine planning and monitoring functions. These findings helped define intervention priorities around service location, outreach, communication, and community linkage. The experience highlights the importance of combining routine coverage data with local and end-user perspectives to identify hidden equity gaps and understand the contextual barriers affecting immunization uptake in urban underserved communities.

#### Embedding continuous learning enables re-diagnosis and re-design

The LxD approach shifted problem-solving from identifying static barriers to continuously and more deeply understanding and addressing multiple root causes, enabling more responsive solutions to the changing realities of underserved communities. In Woreda 14, diagnosis based on caregiver experiences, community actors, and frontline providers showed that improving physical access through the Community Vaccination Hubs was insufficient on its own, as low trust, linguistic barriers, minimal access to information, and sociocultural isolation impeded service uptake. These gaps (e.g Box 4) were identified through cTWG meetings, facility reviews, site visits, caregiver feedback, and routine data, triggering further diagnosis and adaptation. Diagnosis was therefore revisited during implementation; co-design continued beyond initial development, and existing review platforms and the cTWG provided mechanisms for actors to jointly review emerging problems and adapt implementation. The practical lesson is to treat diagnosis and co-design as iterative processes, using routine data to identify gaps and end-user and implementation experience to understand and respond to why they persist.

#### Reaching underserved populations requires functional links between communities and the health system

Diagnosis in Woreda 14 identified a two-way gap: caregivers lacked information and support to access services, while the health system had limited visibility of underserved households. Addressing this gap required community actors and former ZD caregivers take on connecting functions beyond demand creation, including identifying ZD children, mobilizing caregivers, providing language and navigation support, and bringing community concerns into health-system discussions. In Woreda 14, community representatives, ECD workers, former ZD caregivers, and language-matched peers helped connect households to services, while the cTWG and health-system review platforms enabled community information to inform health-system action. These functions strengthened both sides of the connection, helping the health system identify and respond to underserved communities’ needs. The practical implication is that reaching underserved populations requires not only physical access to services but also functioning mechanisms for information, needs, and action to move between communities and the health system.

#### Sustained engagement of health-system actors builds local capability to apply LxD

Continuous involvement of health managers, frontline health workers, and community stakeholders in driver identification, co-creation, implementation, review, and adaptation strengthened ownership and built the capacity to address ZD drivers through iterative learning. This capability was demonstrated in Woreda 14, where stakeholders adapted interventions by repurposing community policing facilities as outreach sites, mobilizing transportation to sustain outreach services, and advocating for construction of a health center. The experience subsequently enabled the Sub-City Health Office to extend LxD processes to Woreda 2 and Woreda 9 to address additional immunization challenges within routine program implementation, with limited external technical support. These findings suggest that sustained engagement can build the institutional capability needed to sustain and scale LxD beyond the project period and potentially apply it to other health programs when embedded within routine planning, review, and decision-making systems while its transferability without external technical and financial support require additional evidence.

#### Urban Slum Immunization Services Require Dedicated and Recognizable Service Points

Unlike rural settings, where simple shades or kebele offices may serve as outreach locations, securing dedicated outreach sites in urban slums is often challenging and requires multisectoral collaboration. In Woreda 14, repurposing community-policing spaces for the Kersa Bella and Mango outreach sites created reliable, community-recognized service points for regular vaccination. This experience demonstrates that dedicated outreach sites are essential for ensuring consistent access to immunization services in underserved urban communities while specific arrangement may vary by context.

#### Bundling Immunization with Health Services Builds Broaders Reach

In Woreda 14, vaccination was integrated with child health services, NCD screening, and treatment linkages during outreach. This broadened the range of services available to households and attracted different household members, including fathers, while allowing several services to be delivered through the same outreach platform. Experience suggests that, in urban underserved communities with multiple unmet health needs, integrating immunization with other relevant services can increase the relevance and reach of health services.

### Recommendations

Evidence from the Addis Ababa LxD implementation indicates that integrating LxD principles into intervention design and implementation helped address key drivers of ZD status and improve service uptake among underserved populations. These findings highlight the potential of LxD to strengthen routine immunization and broader health programs in complex settings. Based on our experience, we present recommendations at both programmatic and health system levels to inform future adaptation and scale-up.

#### Program level

First, RI programs should engage communities as partners, not only service recipients, throughout implementation. Although the national Reaching Every District/Community (RED/REC) guideline stress community engagement,^59^ operationalizing and sustaining meaningful collaboration remains challenging, particularly in urban settings. Community members and end users should be active partners in diagnosing problems, co-designing and implementing solutions, and reviewing implementation, rather than only recipients or sources of feedback. Practical participatory tools can facilitate this: the 5 Whys to explore root causes, brainstorming to generate solutions, and How Might We (HMW) questions to turn challenges into opportunities for action. Integrating these tools into existing RED/REC processes and community review platforms can strengthen collective problem-solving and shared decision-making.

Second, program managers and implementers should conduct problem diagnosis at the lowest feasible administrative level by systematically mapping community settlements with their sociodemographic characteristics, as well as conducting person-centred data collection and analyses reflective of local realities (e.g., structured root cause analysis, such as Five Whys or Fishbone Analysis). This granular approach helps identify who is being missed and why, uncover barriers masked by aggregate coverage data, and inform targeted interventions for ZD and UI children in underserved communities.

Third, integrate continuous review mechanisms into RI programs by leveraging existing structures, such as Performance Monitoring Teams (PMTs) and Quality Improvement Teams (QITs), would strengthen regular data and performance review, reflection, and action. Embedding continuous feedback and evidence-based decision-making into routine performance reviews enables programs to proactively address evolving barriers and ensure immunization services remain responsive, equitable, and effective in reaching underserved populations.

Fourth, Health managers should map stakeholders and resources at the planning and design stage, engage them to build ownership and clarify roles, and update the mapping as new challenges arise. Partners can contribute facilities, transportation, personnel, or communication networks, supporting stronger, locally led delivery.

Fifth, Health programs beyond ZD initiatives may benefit from integrating LxD principles into routine planning, implementation, and review processes. However, the resources and level of effort required should be adapted to local contexts, program priorities, and available capacity, with a streamlined LxD model offering a potentially feasible approach for broader implementation. A leaner LxD model^60^implementation guide have been developed to help programs retain the core principles of LxD while simplifying their application and integrating them into existing health system structures and routine workflows. This provides a practical reference for programs seeking to adopt LxD without necessarily implementing the full approach.

#### Policy level

First, revisiting the role of outreach in urban settings could markedly expand service uptake and equity. Urban immunization programs often follow a static delivery model that assumes most people can reach health facilities. The Woreda 14 LxD experience showed that outreach can bridge major access gaps, particularly in rapidly urbanizing areas and informal settlements. RI programs and policies should therefore consider community-based outreach options, especially in urban slums and areas where infrastructure cannot support convenient, continuous care for rapidly changing populations.

Second, more formalized guidance on urban RI delivery could benefit in Addis Ababa and big cities. We recommend that the MOH, with immunization partners, develop a national urban RI strategy or guide providing a framework for planning, implementing, monitoring, and resourcing services that reach all segments of dynamic, diverse, and rapidly growing cities. It should build on implementation experiences, study findings, and resources such as the UNICEF urban immunization toolkit^61^.

### Limitations

This program case study has several limitations. First, implementation focused mainly on one woreda in the NSL sub-city, so specific findings may not apply directly to settings with different socioeconomic, demographic, or health system characteristics. Nevertheless, higher-level insights, such as the role of outreach in urban contexts and LxD approach, offer transferable programmatic lessons for other locations seeking to better address local needs and priorities in underserved communities.

Second, the Optimize Outreach Services intervention had a fairly short assessment duration (∼13 months, from January 2025 to February 2026). Accordingly, our ability to better understand longer-term intervention sustainability, scalability, and impacts on vaccination uptake are limited as well. Embedding a prospective implementation research design into future efforts should be prioritized, especially if the community-based urban outreach delivery model and/or the broader LxD approach is expanded elsewhere.

Third, our ability to evaluate causal effects of the overall intervention was limited by the absence of comparison sites; furthermore, we could not assess the contribution of individual components due to its integrated nature. As such, findings presented in this study should be viewed as largely descriptive and focused on implementation outcomes, not intervention impact.

## Conclusion

This program case study demonstrates that the Optimized Outreach Service intervention, as developed through a LxD approach, helped identify and reach zero-dose (ZD) children missed by RI in Addis Ababa, reaching 100 ZD children in the intervention area between January 2025 and February 2026. Problem identification, co-creation with end users, and continuous review revealed why barriers persisted that routine data had missed, and enabled adaptation when initial solutions fell short. Active co-design and co-implementation-built health-system capability and fostered local ownership among community and health-system actors. The transferable lesson is the process: understand why populations are missing, co-design solutions with them, and use routine learning to adapt delivery. Program managers, the MOH and the RHBs can adapt this approach to other settings serving underserved populations. Sustaining it will require integration into routine health-system processes, along with the capabilities and resources needed for continued learning and adaptation.

## Data Availability

All data produced in the present study are available upon reasonable request to the authors

## Ethical Considerations

Permission for this study was granted by the Federal Ministry of Health of Ethiopia at national, regional, and local levels for intervention and data collection activities. Ethical review for the study was granted by the Ethiopian Public Health Association (EPHA)’s institutional review board (protocol reference number EPHA/00/333/24). Informed consent for focus group discussions, key informant interviews, and costing surveys was collected by signature for all participants included in the study results.

## Authors contributions

DD: Conceptualization, [Methodology](https://credit.niso.org/contributor-roles/methodology/), Formal Analysis, visualization, investigation, supervision, Project administration, [Writing – original draft](https://credit.niso.org/contributor-roles/writing-original-draft/), [Writing – review & editing](https://credit.niso.org/contributor-roles/writing-review-editing/); AA: Conceptualization, [Methodology](https://credit.niso.org/contributor-roles/methodology/), Formal Analysis, visualization, investigation, supervision, Project administration, [Writing – original draft](https://credit.niso.org/contributor-roles/writing-original-draft/), [Writing – review & editing](https://credit.niso.org/contributor-roles/writing-review-editing/); YT: Conceptualization, [Methodology](https://credit.niso.org/contributor-roles/methodology/), Formal Analysis, visualization, investigation, supervision, Project administration, [Writing – original draft](https://credit.niso.org/contributor-roles/writing-original-draft/), [Writing – review & editing](https://credit.niso.org/contributor-roles/writing-review-editing/); NT: Conceptualization, [Methodology](https://credit.niso.org/contributor-roles/methodology/), Formal Analysis, visualization, investigation, supervision, Project administration, [Writing – original draft](https://credit.niso.org/contributor-roles/writing-original-draft/), [Writing – review & editing](https://credit.niso.org/contributor-roles/writing-review-editing/); HB: Conceptualization, [Methodology](https://credit.niso.org/contributor-roles/methodology/), Investigation, funding acquisition, [Project administration](https://credit.niso.org/contributor-roles/project-administration/), [Supervision](https://credit.niso.org/contributor-roles/supervision/), [Writing – review & editing](https://credit.niso.org/contributor-roles/writing-review-editing/); RB**: C**onceptualization, [Methodology](https://credit.niso.org/contributor-roles/methodology/), Investigation, funding acquisition, [Project administration](https://credit.niso.org/contributor-roles/project-administration/), [Supervision](https://credit.niso.org/contributor-roles/supervision/), [Writing – review & editing](https://credit.niso.org/contributor-roles/writing-review-editing/); TM: Conceptualization, [Methodology](https://credit.niso.org/contributor-roles/methodology/), Investigation, funding acquisition, [Project administration](https://credit.niso.org/contributor-roles/project-administration/), [Supervision](https://credit.niso.org/contributor-roles/supervision/), [Writing – review & editing](https://credit.niso.org/contributor-roles/writing-review-editing/); MH: Conceptualization, Supervision, [Writing – review & editing](https://credit.niso.org/contributor-roles/writing-review-editing/); TO: Conceptualization, Supervision, [Writing – review & editing](https://credit.niso.org/contributor-roles/writing-review-editing/); JCG: : Conceptualization, [Writing – review & editing](https://credit.niso.org/contributor-roles/writing-review-editing/); MT: : Conceptualization, Supervision, [Writing – review & editing](https://credit.niso.org/contributor-roles/writing-review-editing/); IH: Conceptualization, Supervision, [Writing – review & editing](https://credit.niso.org/contributor-roles/writing-review-editing/); TA: Conceptualization, Supervision, [Writing – review & editing](https://credit.niso.org/contributor-roles/writing-review-editing/); MT: Conceptualization, Supervision, [Writing – review & editing](https://credit.niso.org/contributor-roles/writing-review-editing/); KD: Conceptualization, Supervision, [Writing– review & editing](https://credit.niso.org/contributor-roles/writing-review-editing/); SM : Conceptualization, Supervision, [Writing – review & editing](https://credit.niso.org/contributor-roles/writing-review-editing/); MA: Conceptualization, Supervision, [Writing – review & editing](https://credit.niso.org/contributor-roles/writing-review-editing/); YL: Conceptualization, Supervision, [Writing – review & editing](https://credit.niso.org/contributor-roles/writing-review-editing/); NY: Conceptualization, [Methodology](https://credit.niso.org/contributor-roles/methodology/), Formal Analysis, [Writing – review & editing](https://credit.niso.org/contributor-roles/writing-review-editing/); JS: Conceptualization, [Methodology](https://credit.niso.org/contributor-roles/methodology/), Formal Analysis, [Writing – review & editing](https://credit.niso.org/contributor-roles/writing-review-editing/); FA: Conceptualization, [Methodology](https://credit.niso.org/contributor-roles/methodology/), Formal Analysis, visualization, investigation, supervision, Project administration, [Writing – original draft](https://credit.niso.org/contributor-roles/writing-original-draft/), [Writing – review & editing](https://credit.niso.org/contributor-roles/writing-review-editing/)

## Declaration of AI Use

The authors declare that no artificial intelligence (AI) tools were used in the analysis of data, interpretation of findings, or the development of the scientific content, conclusions, or recommendations presented in this manuscript. Claude AI tool was used solely for language refinement and editorial improvement across sections of the paper. The authors take full responsibility for the accuracy, integrity, and content of the manuscript.

## Acknowledgments

The authors would like to acknowledge the Gates Foundation, whose technical and financial support made the design and implementation of this work possible. We extend our sincere appreciation to health authorities at the Ministry of Health, Addis Ababa Regional Health Bureau, Nifas Silk Lafto Sub-city health office, Woreda 1 (Lebu) HC and Woreda 11 (Hana Mariam) HC for their leadership, coordination, and sustained engagement throughout the implementation of learn-by-doing (LxD) in the Zero-Dose Learning Agenda. Their commitment to implement new ways of working, facilitate integration within existing systems, and participate in continuous learning platforms was critical to the success of this effort. We are deeply grateful to the community participants, including zero-dose caregivers, community representatives, and local actors, whose insights, experiences, and active involvement shaped every stage of the process. Their role went far beyond participation; they were central to problem identification, co-creation of solutions, and ongoing learning, ensuring that the work remained grounded in lived realities. The authors would like to extend their sincere gratitude to PATH Living Labs for their support particularly in capacity building on human-centered design and the technical assistance they provided, which significantly contributed to the successful implementation of LxD approaches in this context.

The authors gratefully acknowledge the strategic and technical input provided by many individuals throughout the ZDLA work, including, but not limited to, Liya Wondewossen, Frank DelPizzo, Nahad Sadr-Azodi, Jessica Shearer, and Chris Wolff.

Lastly, the authors and the CHAI Ethiopia vaccine team gratefully acknowledge the late Eshetu Kidane, who passed away before the publication of this work. As a consultant, he made immense contributions to the conceptualization of the study, data collection and analysis, and interpretation of the study findings.

