## Supplementatry file for "Bridging Vaccination Barriers for Zero-Dose Children in Urban Slums: Experiences from Implementing Human-Centered Design with Continuous learning in Addis Ababa, Ethiopia": Supplementary files_Bridging vaccination barriers for ZD children in Urban slum.docx

Table of content

| **Supplementary Tables** | | **Page** |
| --- | --- | --- |
| Supplementary Table 1 | Initial ZD driver themes and prioritized root causes, with linked intervention conceptions in Woreda 14, Nifas Silk Lafto sub-city, Addis Ababa, Ethiopia | 2 |
| Supplementary Table 2 | Summary of Optimized Outreach Services intervention components | 8 |
| Supplementary Table 3 | Intervention Change Log Template. | 9 |
| Supplementary Table 4 | Monitoring, Evaluation and Learning plan for Optimize Outreach Services intervention | 11 |
| Supplementary Table 5 | Routine immunization doses delivered, January 2025-February 2026 | 12 |
| Supplementary Table 6 | Integrated health services delivered, January 2025-February 2026 |  |
| **Supplementary Figures** | | |
| Supplementary Figure 1 | Overview ofIntervention co-creation process, Woreda 14, Nifas Silk Lafto sub-city, Addis Ababa, Ethiopia. | 6 |
| Supplementary Figure 2 | Detail concept sheet for Advocacy for Resources for outreach services component of Optimize Outreach Services intervention | 7 |
| Supplementary Figure 3 | Theory of Change for Optimize Outreach Services intervention | 10 |

**Supplementary Table 1: Initial ZD driver themes and prioritized root causes, with linked intervention conceptions in Woreda 14, Nifas Silk Lafto sub-city, Addis Ababa, Ethiopia.** Driver themes were generated based on qualitative insights from a range of end users from June 2024 to August 2024 and are organized by EGH Vaccine Delivery Framework domains (Intent, Access, Readiness, and Service Delivery). Rows highlighted in light blue reflect prioritized drivers and corresponding root causes identified by end users, and for which intervention concepts were brainstormed during co-creation processes. Rows highlighted in a darker blue reflect prioritized drivers, root causes, and intervention concepts that ultimately were selected to be developed into intervention prototypes.

| **Sub-domain** | **Identified driver theme and illustrative quotes** | **Identified root causes for prioritized drivers (user group perspective)** | **How might we (HCW) statement** | **Prioritized intervention concepts via co-creation (user group perspective)** |
| --- | --- | --- | --- | --- |
| **EGH Domain: Intent** | | | | |
| **Awareness & Knowledge** | **Limited actionable knowledge of vaccines and schedules**  ZD caregivers have general awareness of vaccination benefits but lack practical understanding of schedules, doses, eligibility, and completion requirements, limiting consistent service utilization  “Most parents know vaccines are good, but many don’t know when to bring the child…” (Community Representative) | Community-based platforms (e.g. women’s groups) are not effectively engaged or capacitated to deliver accurate immunization information  (**ZD mothers user Group**) | How might we strengthen community platforms to provide trusted and accessible vaccine information to mothers? | Conduct house-to-house education and awareness for mothers (**ZD mothers**) |
|  | **Misconceptions about vaccines and vaccine-preventable diseases**  Incorrect or incomplete understanding about vaccines persist, contributing to confusion, uncertainty, and reduced confidence in vaccination decisions  “Some say they also prevent malaria… I am not sure.” (ZD father) | Limited engagement of fathers in immunization programs lead to low awareness and misconceptions (**ZD fathers User Group**) | How might we engage fathers as active participants in immunization to improve their knowledge and involvement? | Establish father-to-father discussion groups on child immunization (**ZD fathers)** |
|  | **Weak navigation support in urban settings**  Newly relocated caregivers lack information on where and how to access vaccination services  “We moved here recently, and no one told us where to go.” (ZD mother)- |  |  |  |
|  | **Disruption due to relocation and displacement**  Migration interrupts continuity of care and reduces awareness of services particularly among families newly arrived in urban informal settlements.  “We don’t know where to go…if we need services” (ZD mother) |  |  |  |
| **Attitudes & Perceptions** | **Superficial understanding of vaccination benefits**  Vaccination is perceived as important but not prioritized due to limited understanding of disease prevention and perceived urgency of vaccination  “Vaccines are important, but I cannot always think of them first.” (ZD mother) | Limited capacity of community leaders and structures to effectively deliver tailored immunization messages (**Community representatives**) | How might we empower community leaders to effectively promote immunization within their communities? | Organize community dialogues (e.g., coffee ceremonies) on immunization (**Community representatives)** |
| **Agency** | **Gendered decision-making dynamics limit timely vaccination**  Fathers often control decisions while mothers are expected to implement, creating delays and coordination challenges  “In my house, I decide… she takes care of the details.” (ZD father) |  |  |  |
|  | **Limited caregiver agency among vulnerable groups**  Single mothers and socially isolated caregivers face additional constraints in accessing vaccination services due to lack of social and practical support, limiting their ability to independently navigate and complete service utilization  “I don’t have anyone to help me… I cannot even go to the health center alone” (ZD mother) |  |  |  |
| **Norms** | **Weak social norms supporting vaccination**  ZD caregivers delay vaccination due to reliance on social proof and waiting for others to act first  “They wait to see others vaccinate before going themselves. Without examples, they hesitate.” (HCW) |  |  |  |
| **EGH Domain: Access** | | | | |
| **Accommodation and Acceptability** | **Competing livelihood priorities and time constraints**  Daily work and household responsibilities limit ZD caregivers’ ability to attend vaccination services, particularly when services require long waiting times  “Waiting all morning is hard…as we have to be working” (ZD father)    “Parents often have to choose between working and waiting at the health center; this affects attendance.” EPI Manager |  |  |  |
|  | **High indirect costs (transport, time, lost income)**  Although vaccines are free, indirect costs create significant financial barriers for ZD caregivers  “I cannot afford to pay for taxis.” (ZD mother)  “I must work to feed my children; If I skip work, my children go hungry.” (ZD mother) | Immunization services are not planned with community input, leading to increased indirect costs (transport, time, lost income) for caregivers (**ZD mothers)** | How might we bring immunization services closer to underserved communities to reduce indirect costs for mothers? | Engage community leaders to select suitable vaccination sites **(ZD mothers)** |
| **Structural Barriers** | **Lack of Health Facility/vaccination services in Woreda 14**  Absence of nearby or dedicated vaccination sites limits access in underserved areas. (*Note:* Woreda 14 is a newly established woreda that was separated from Woreda 1 in 2023)  “There is no nearby facility that is dedicated to serving our woreda.” (Community Representative) | Resource allocation fails to account for underserved urban populations **(EPI/Health managers)** | How might we ensure equitable distribution of immunization services in urban informal settlements? | Advocate for increasing funding for outreach activities **(EPI/Health Managers)** |
|  | **Long distance to vaccination sites**  Health facilities are located far from underserved communities, limiting physical access  “The health center is far from where we live, so it is difficult to take the child there regularly.” ZD father | Vaccination site planning does not systematically involve community members, including fathers (**ZD fathers)** | How might we involve fathers and communities in planning sessions and selecting convenient vaccination sites so that they have easy access to vaccination service? | Organize outreach vaccination services in underserved areas **(ZD fathers)** |
|  | **Complex transportation pathways**  Multiple transport steps and fragmented routes discourage caregivers from completing vaccination visits  “Families take multiple taxis… some just give up before reaching the health facility.” (Community Representative) |  |  |  |
| **EGH Domain: Readiness** | | | | |
| **Workforce** | **High workload and limited HCW capacity**  High client volumes and limited staffing reduce service efficiency and provider responsiveness  “We are overwhelmed… There is only a small team to vaccinate many children, leading to stress for everyone.” (HCW) | “Insufficient human resources and lack of vehicle and funding result in concentration of clients at health facilities” **(HCWs)** | How might ensure HCWs have access to resources to deliver immunization services reduce workload at fixed facilities? | Provide outreach vaccination services to hard-to-reach vaccination areas **(HCWs)** |
|  | **Weak community health workforce presence**  Limited availability of health extension workers reduces outreach, follow-up, and community-level engagement, which is due to lack of health facility in Woreda 14  “Without health extension workers, families rely on neighbors for information, which is not always accurate.” (Community Representative) |  |  |  |
| **Supply** | **Intermittent vaccine and supply constraints**  Occasional stockouts and logistical issues although not constant, disrupt service continuity and require repeat visits  “Sometimes vaccines are out of stock due to high demand or supply delays; families must return multiple times.” (EPI Manager) |  |  |  |
| **EGH Domain: Service Delivery** | | | | |
| **Session Availability and Planning** | **Weak demand generation and communication systems for mobilization and connections to RI services**  Lack of tailored, context-specific communication reduces awareness and demand particularly in the absence of community-based health workers  “We assume most people in the city are aware, so we don’t always focus on community-level awareness creation.” (EPI Manager)  “There is no organized system to inform or remind families about vaccination services in this area.” (Community Representative) | Top-down communication approaches and limited HCW capacity in community engagement result in weak demand generation **(EPI/Health managers)** | How might we co-design community-driven communication strategies to increase immunization demand? | Develop guidelines for effective community engagement **(EPI/Health managers)** |
| **Service Quality** | **Poor interpersonal communication and counseling quality**  Health workers do not consistently provide full counseling due to assumptions that caregivers already understand vaccination processes  “We think they already know, so miss to explain everything to everyone” (HCW) |  |  |  |
| **Service Experience** | **Long waiting times reduce service utilization and contribute to poor service experience**  Extended waiting times at neighboring health centers discourage caregivers and lead to missed or incomplete vaccination visits which is due high client flow to health facilities.  “We wait hours… sometimes we go home without getting the vaccines.” ZD father  “Even when we arrive early, we wait for a long time before receiving services.” ZD mother  “All services are given at the facility, which makes it difficult for families who live far to access vaccination.” (Community Representative) | Over-reliance on fixed facilities and No outreach services in Woreda 14 leads to overcrowding and inefficiencies (**Community representatives)** | How might ensure the community has easy access to immunization services to reduce waiting times at health facilities? | Establish accessible and fixed vaccination sites with local administration **(Community representatives)** |
|  | **Negative provider–client interactions**  Disrespectful or judgmental interactions reduce trust and discourage return visits  “They scolded me because I delivered at home. I don’t want to go back.” ZD mother |  |  |  |

**Supplementary Figure 1. Overview ofIntervention co-creation process, Woreda 14, Nifas Silk Lafto sub-city, Addis Ababa, Ethiopia.**

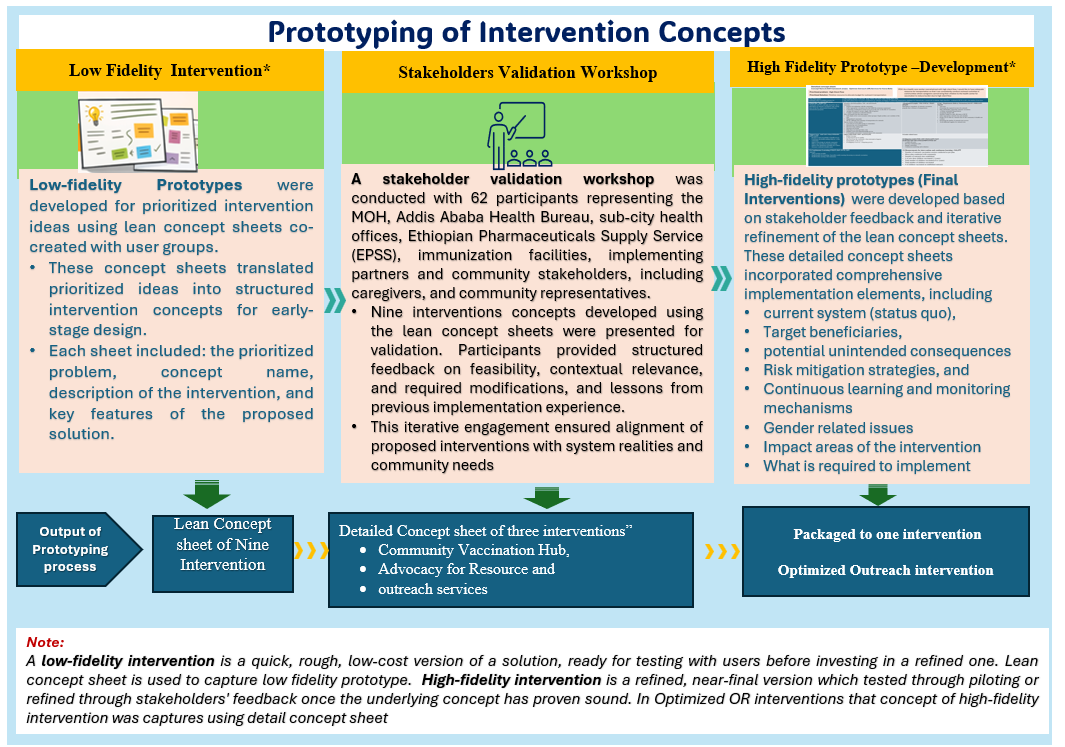

**Supplementary Figure 2: Detail concept sheet for Advocacy for Resources for outreach services component of Optimize Outreach Services intervention**

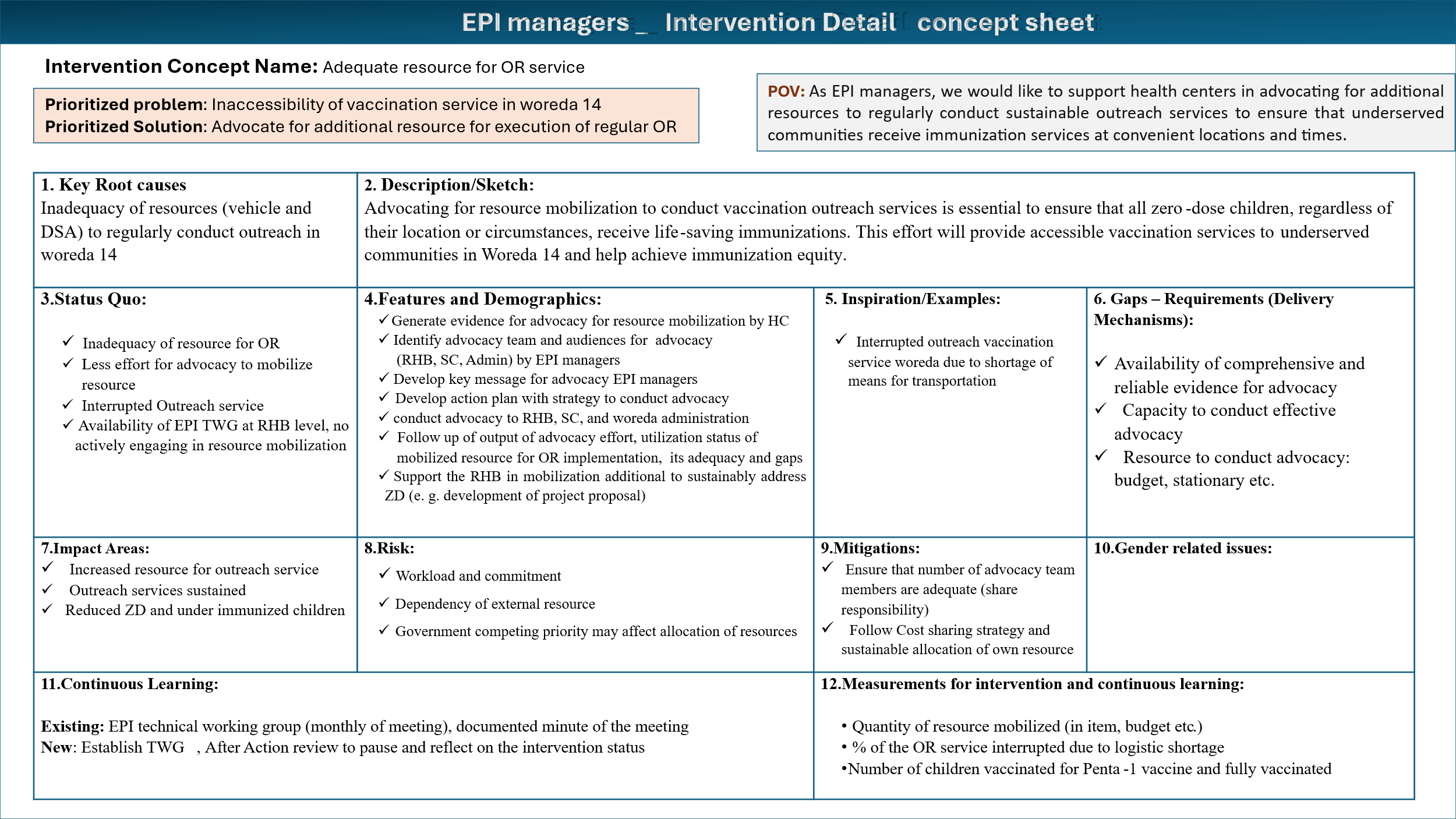

**Supplementary Table 2: Summary of Optimized Outreach Services intervention components**

| **Intervention component** | **Intervention summary** | **Primary driver(s) of ZD to be addressed** | **Key intervention implementation features** |
| --- | --- | --- | --- |
| Community Vaccination Hubs | Community-based outreach site that sought to bring services closer to underserved communities while strengthening local ownership and responsiveness of outreach delivery | - Low physical access to vaccination services due to a lack of a designated health center in Woreda 14 and no vaccination services - Immunization sites are not typically planned with community inputs, which can lead to high indirect costs for caregivers | - Implementation and iteration are designed to be led by a Community Technical Working Group (cTWG) comprised of community representatives, ZD families, community representatives, women’s associations, and healthcare workers for both health centers. - cTWG will identify potential outreach service delivery sites that are accessible, safe, and acceptable to the population through participatory processes. Existing community spaces, where appropriate, will be repurposed to serve as temporary vaccination and integrated service delivery hubs. - The cTWG will support site preparation and facilitate community mobilization, manage client flow during service sessions, and assist in the identification of zero-dose children. - cTWG will serve as the community-level continuous review platform, meeting monthly to review implementation progress and regularly liaising with health centers supporting outreach services to address emergent challenges or needs experienced by underserved communities in Woreda 14 |
| Integrated outreach service delivery | Provision of integrated outreach services, including routine immunization and broader services for children (i.e nutrition screening, vitamin A, early childhood development services, deworming) and adults (i.e., family planning, cervical cancer screening, hypertension and diabetes screening) | - Long wait times at health centers due to overcrowding and high client volumes - Over-reliance on fixed services at neighboring health centers and no routine outreach services, resulting in poor alignment with realities of urban slum communities | - Health center will update immunization microplanning in consultation with communities to identify appropriate outreach sites, schedules, and determine the frequency of outreach session - The health center will ensure availability of adequate vaccines, logistics, and staff to conduct outreach services - Strengthen community engagement & communication for outreach service - HC will coordinate with NSL sub-city health office to secure transportation support |
| Advocacy for outreach resourcing | Sub-city, and/or regional advocacy by EPI/health managers to secure resources to support regular, predictable outreach services in Woreda 14 | - Structural and health system constraints affecting the availability of sustainable urban outreach services, including limited transportation, insufficient operation funding, and competing workforce demands - No designated health center in Woreda 14 due to restructuring of administrative boundaries in 2023 | - NSL sub city health office will mobilize finance and non-financial resource (e.g transportation for outreach implementation - Strengthen coordination across administrative levels - Advocate longer-term initiatives such securing land and budget allocations to build a health center |

**Supplementary Table 3: Intervention Change Log Template.**

| **Quarter** | **Date** | **Intervention** | **What worked?** | **What didn't work?** | **Source of Information (e.g. supervision log, AAR)** | **How did you adapt/iterate?** | **Status and date completed** | **What happened as a result?** |
| --- | --- | --- | --- | --- | --- | --- | --- | --- |

**Supplementary Figure 3: Theory of Change for Optimize Outreach Services intervention**

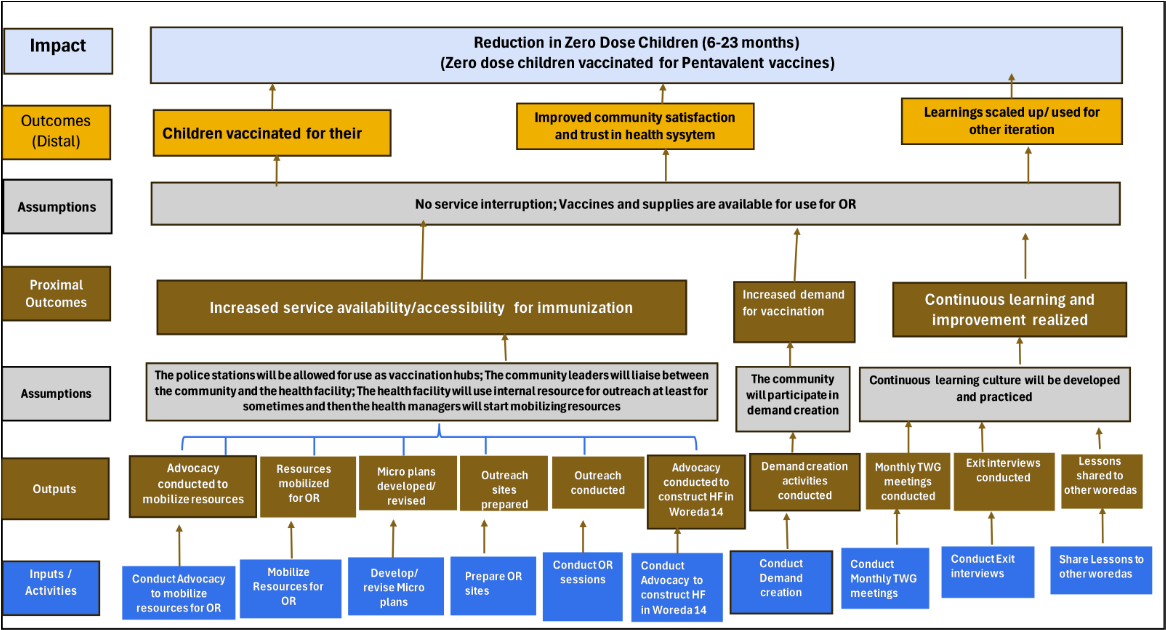

**Supplementary Table 4: Monitoring, Evaluation and Learning plan for Optimize Outreach Services intervention**

| **Result statement** | **Indicators** | **Frequency of data collection** | **Data source** | **Baseline** | **Target** |
| --- | --- | --- | --- | --- | --- |
| Reduced zero dose children | Number of zero dose children vaccinated | Monthly | EPI registration  book/ tally sheet | NA | 28 |
| Increased resource for outreach service | Resources mobilized (Y/N) | Quarterly | Reports | NA | Yes |
| Outreach services conducted regularly | # of OR sessions conducted | Monthly | Reports | NA | 24 |
| Increase in service satisfaction of ZD family | % of care givers who are satisfied with the services | Quarterly | Exit Interview | 40% | 70% |
| Decrease in % of care givers who travel more than 30 minutes | % of care givers who travel more than 30 minutes | Quarterly | Exit Interview | 53% | 10% |
| Increased partnership to solve woreda 14 immunization related problems | Number of regular cTWG meetings conducted | Monthly | Meeting Minutes | NA | 12 |
| Continous Learnign and improvement realized learnings used for iteration | Learnings Scaled UP | Once | Reports | NA | Yes |

**Supplementary Table 5. Routine immunization doses delivered, January 2025-February 2026**

| **Indicator** | **Children < 1 year** | **Children ≥ 1 year** |
| --- | --- | --- |
| BCG vaccine | 50 | N/A |
| Pentavalent vaccine (DPT-HepB-Hib), first dose (Penta1) | 79 | 100 |
| Pentavalent vaccine (DPT-HepB-Hib), third dose (Penta3) | 63 | 59 |
| Measles-containing vaccine 1 (MCV1) | 155 | 203 |
| Measles-containing vaccine 2 (MCV2) | N/A | 386 |

**Supplementary Table 6. Integrated health services delivered, January 2025-February 2026**

| **Indicator** | **Total volume** | **Additional notes on services delivered** |
| --- | --- | --- |
| **Child health services (children under-5)** | | |
| Vitamin A supplementation | 564 |  |
| Deworming treatments | 493 |  |
| Nutrition screening | 167 | 3 children identified through nutrition screening were referred to the health center for further evaluation and treatment. |
| **Adult health services** | | |
| Family planning services | 89 |  |
| Cervical cancer screening | 172 | 6 women were referred for further assessment, with 3 receiving a confirmed diagnosis and onward linkages to treatment |
| Hypertension screening | 120 | 6 individuals with elevated blood pressure were referred for further assessment and management |
| Diabetes mellitus (DM) screening | 121 | 1 individual screened positive for DM and was referred to the linked HC for further management. |
